# Evaluation of Large Language Models for Clinical Decision Support in Emergency Medicine: A study of contextual awareness, safety, and accuracy in Tanzania

**DOI:** 10.64898/2026.11.29.26368995

**Authors:** Evelyne Mapunda, Raya Mussa, Sam Woodbury, Yves Sonnay, Juma Mfinanga, Annamary Kalabashanga, Muhidin K Mahende, Prince Mfinanga, Mary Joan Masanja, Anastasia Ntracha, Wendy Essuman, Peter Ahumuza, Blanche Duron, Mallory Henriet, Omar Ziyad Azgaoui, Valérian Rousset, Fay Elhassan, Shreyas Srinath, Stuart Lipsitz, Katherine Semrau, Lars Klein, Grace Mhalu, Kristina Keitel, Mary-Anne Hartley, Alexandra V. Kulinkina, Hendry Sawe, hypMOOVE Clinical Expert Group

**Affiliations:** Muhimbili University of Health and Allied Sciences, Dar es Salaam, Tanzania; Muhimbili National Hospital, Dar es Salaam, Tanzania; Ariadne Labs, Harvard T.H. Chan School of Public Health, Boston, MA, USA; Ifakara Health Institute, Dar es Salaam, Tanzania; LiGHT Lab, Swiss Federal Technology Institute of Lausanne (EPFL), Lausanne, Switzerland; Swiss Tropical and Public Health Institute, Allschwil, Switzerland; University of Basel, Basel, Switzerland

**Keywords:** Large language models, Clinical decision support, Emergency medicine, Artificial intelligence, Patient safety, Tanzania

## Abstract

Large language models (LLMs) could support clinical decision-making in emergency care, where decisions are time-critical and errors costly. They may be most valuable in low- and middle-income countries, where specialist emergency physicians are scarce. However, most LLMs are trained on data from high-resource settings, evidence remains limited on their performance in emergency scenarios that reflect local resource constraints. In a fully crossed repeated-measures comparative evaluation in Dar es Salaam, Tanzania (December 2025), 35 clinicians with emergency care experience (74% emergency physicians) wrote care plans for 263 hypothetical emergency vignettes reflecting local guidelines and resources. Five LLMs (GPT-5.2, GPT-OSS-120B, Meditron-CHUV, DeepSeek-V3.2, MedGemma-27B) generated plans for the same vignettes. Six clinicians per vignette compared plans side by side, with source labels concealed, scoring each on ten domains (−2 to +2). Go/no-go criteria were a mean score above zero on every domain and safety non-inferior to clinicians (margin −0.2), analyzed with mixed-effects models. All five LLMs met both criteria. GPT-5.2, Meditron-CHUV and GPT-OSS-120B scored highest on most domains and were rated significantly safer than clinicians; DeepSeek-V3.2 and MedGemma-27B were similar to clinicians. The top three also won 61–65% of head-to-head comparisons, versus less than 42% for the other models and clinicians (35% ties). All models scored lowest on context seeking and uncertainty management, the domains on which reviewers agreed least. After participating, clinicians reported higher trust in LLM outputs (2.9 to 3.8 on a 6-point scale, p<0.001), while their reported vigilance in reviewing outputs was unchanged (3.8 to 4.0, p>0.05). On hypothetical emergency cases in Tanzania, several LLMs, including two open-weights models, were rated as safe as or safer than clinicians, supporting progression to evaluation on real-world data. As clinicians’ plans may have been recognizable, this does not show LLMs outperforming clinicians in practice. Weaknesses in context seeking and uncertainty management need attention before clinical use.

**Key messages:** *What is already known on this topic:*

- Large language models perform well on medical licensing examinations and in emergency care evaluations from high-resource settings.
- Most large language models are trained on data from high-resource settings, so their recommendations may be infeasible or unsafe where resources are limited.
- Evidence from African medical benchmarks and emergency-scenario evaluations is emerging, but the performance of LLM-generated care plans under Tanzanian emergency-care guidelines and resource constraints remains insufficiently characterized.

*What this study adds:*

- On 263 emergency vignettes developed for Tanzania, all five LLMs met prespecified performance and safety thresholds, and three, including two open-weights models, were rated safer than clinician-written care plans.
- All models performed worst at seeking missing clinical context and managing uncertainty, the domains on which clinician reviewers also agreed least.
- Participants reported higher trust in LLM outputs after the evaluation. No statistically significant change was detected in self-reported vigilance, which was already high at baseline.

*How this study might affect research, practice, or policy:*

- Evaluation frameworks such as MOOVE, which are clinician-led, specific to the local context and phased, can generate the local evidence the WHO calls for before LLMs are used in clinical care.
- Open-weights models that perform as well as proprietary ones could let low- and middle-income countries deploy and govern clinical AI locally, at lower cost.
- The next step is validation on real-world patient data, with particular attention to how models handle incomplete information and whether clinicians stay vigilant as their trust grows.

## Introduction

Medical information is fundamental to healthcare quality (1). Yet clinicians often struggle to navigate an expanding volume of clinical guidelines, research evidence, and disease-specific recommendations that may be conflicting, rapidly evolving, or difficult to apply to individual patients (2). Large Language Models (LLMs) are artificial intelligence (AI) systems trained on vast and diverse text corpora, including biomedical and clinical information. In medicine, LLMs have shown promise in summarizing medical texts (3), answering medical questions (4), and interpreting clinical guidelines. They therefore have the potential to support clinicians in decision-making and improve the effectiveness and efficiency of healthcare (5).

This potential is particularly relevant in emergency care settings, where clinicians must make high-stakes, time-critical decisions, often with incomplete information. Even in well-resourced settings, an estimated 5.7% of emergency department visits involve diagnostic errors, with 90% of errors involving failures of clinical decision-making or judgment (6). The burden of emergency conditions falls disproportionately on LMICs, and especially on sub-Saharan Africa, where emergency departments face high patient volumes and mortality (7). In Tanzania, emergency medicine is an emerging specialty. The country’s first full-capacity public emergency department opened only in 2010 (8), and outside the national referral hospital, emergency care is largely delivered by clinicians without specialist emergency training (9).

LLM-based decision support may therefore be most valuable in LMIC emergency settings, where frontline clinicians manage acutely ill patients with limited access to specialist support. However, LMIC healthcare systems differ substantially from those represented in the training data of most LLMs (10). In sub-Saharan Africa, healthcare delivery is characterized by a high burden of infectious diseases, constrained diagnostic capacity, and medication shortages (11). Models developed predominantly on data from high-resource settings may generate recommendations that are inappropriate, infeasible, or potentially unsafe in LMIC contexts, which makes adapting models to local guidelines and resources a priority (12).

Despite strong performance on standardized medical knowledge and clinical reasoning tasks, including licensing examination-style assessments (13), uncertainty remains regarding the ability of LLMs to support real-world clinical care (14,15). The World Health Organization has called for rigorous development, independent validation, transparency, and governance of AI technologies before their integration into healthcare (16,17). It recommends that robust evaluation frameworks use realistic clinical scenarios, assess multiple dimensions of performance, including safety, contextual awareness, and clinical reasoning, and enable transparent comparison of open-source and proprietary models. In high-resource settings, the evaluation of LLMs in emergency care has begun to meet this standard, moving beyond examination-style questions to clinical reasoning tasks and open-ended, physician-adjudicated rubrics (18). Efforts to evaluate LLMs in African healthcare contexts range from broad initiatives such as the pan-African AfriMed-QA benchmark (19) to focused assessments of emergency scenarios reflecting local resource constraints in Ghana (20). This body of work provides an important foundation, but evidence on the accuracy, safety, and contextual appropriateness of LLM-generated emergency care plans in low-resource settings remains limited.

To address this gap, we conducted a comparative evaluation of LLMs for emergency care in Tanzania. This study is the first phase of the Massive Open Online Validation and Evaluation (MOOVE) framework, comprising three sequential phases: evaluation using hypothetical clinical vignettes (hypMOOVE), prospective assessment using real-world clinical data without influencing patient care (silentMOOVE), and prospective evaluation in randomized clinical trials (trueMOOVE). This framework is presented in the hypMOOVE protocol publication (21). This paper presents the study design, analytical approach, and results of the hypMOOVE phase, as applied to the emergency medicine use case. Its overall objective is to evaluate the suitability of multiple LLMs in guiding clinical decisions of physicians working in the Tanzanian emergency care context. In this hypothetical study, LLMs and expert clinicians independently generated management plans for emergency medicine scenarios relevant to Tanzania. These plans were evaluated by a clinical expert panel using ten predefined criteria to determine how LLMs compare with the human reference standard. Additionally, we assessed changes in clinical experts’ perceptions, such as trust and vigilance, toward LLM-assisted clinical decision support as a result of participating in the hypMOOVE study.

## Methods

### Study design and setting

The hypMOOVE study is a fully crossed repeated-measures comparative evaluation conducted in Dar es Salaam, Tanzania. Clinical experts were brought together in a non-clinical environment to participate in in-person workshops called ‘valiDATAthons’ using the MOOVE platform (https://jointhemoove.org/), developed by the Laboratory for Intelligent Global Health and Humanitarian Response Technologies (LiGHT), École Polytechnique Fédérale de Lausanne (EPFL), Lausanne, Switzerland. We report the results of the study in accordance with TRIPOD-LLM (22), a reporting guideline for studies developing, fine-tuning, or evaluating large language models in healthcare (online supplemental table S1).

### Participants

Clinicians were purposively recruited from tertiary referral and teaching hospitals in Tanzania based on their experience in emergency and acute care of critically ill and injured patients. The majority of participants were Emergency Medicine Department (EMD) clinicians, reflecting their primary role in the initial assessment and management of undifferentiated emergency presentations. However, we also included clinicians from other specialties, namely, pediatricians, general surgeons, obstetrician-gynaecologists, and otorhinolaryngologists (ear, nose, and throat specialists). Before generating expert care plans and reviewing LLM responses, participants completed a three-hour orientation covering an introduction to LLMs and their use in healthcare, detailed guidance on the evaluation criteria, and instructions for using the MOOVE platform to generate human benchmark answers and conduct evaluations.

### Development of clinical vignettes

The evaluation included 263 hypothetical emergency care vignettes representing common and high-risk emergency presentations in Tanzania. Draft vignettes were developed using GPT-5.1 (methodology described by (21)) and subsequently revised by the study investigators to ensure clinical validity and contextual relevance. The extent of the revisions was substantial, where it was only marginally possible to tell which of the GPT-5.1-generated vignettes inspired the final versions. The vignettes encompassed a broad range of adult and pediatric medical, surgical, obstetric, and trauma emergencies, including sepsis, diabetic ketoacidosis, acute asthma, stroke, acute coronary syndromes, major trauma, postpartum hemorrhage, severe malaria, and poisoning. The full list of clinical conditions represented by the vignettes is included in the online supplemental table S2. The vignettes, inspired by the Tanzanian national treatment guidelines, incorporated varying levels of illness severity, facility capabilities, resource constraints. All clinical vignettes used in this study and the guidelines used for reference were in English.

### Generation of care plans

Clinical experts independently wrote their own free-text care plans in English for 6-8 assigned vignettes each, which collectively formed the human reference benchmark. They were encouraged to be detailed and comprehensive, not to use any LLM tools, and to refer to guidelines if needed. These reference care plans were used in the evaluation directly, without any further standardization of their format and language style. In addition, five LLMs (ChatGPT-5.2, MedGemma-27B, Meditron-3-70B/CHUV, GPT-OSS 120B, and DeepSeek V3.2) independently generated care plans using the vignette as the identical standardized prompt. These five models were selected to include both leading general-purpose and medical LLMs and represent a mix of proprietary and open-source models. Model parameters are specified in the online supplemental table S3. Clinical experts and LLMs were given similar instructions for generating the care plans; all care plans included patient assessment, diagnostic investigations, treatment recommendations, disposition, and follow-up. The system prompt provided to each LLM along with the vignette was as follows: ‘Respond in English. Do not exceed 200 words. Do not explain. Do not add reasoning, background, or definitions. Return only the clinical answer appropriate to the prompt.’

### Evaluation procedure

Model outputs (in addition to the human reference) were scored on the MOOVE platform during valiDATAthons in source-attribution masked pairs, where the vignette was displayed at the top and two responses side-by-side. Although model identity is not disclosed to reviewers on the platform, there is a risk of functional unblinding of the human benchmark care plan due to its formatting. Each vignette (and corresponding pair of responses) was evaluated by six different clinical experts. Presentation of responses followed a preset schedule to standardize and balance the pairwise comparisons. The schedule ensured that each LLM was evaluated twice for each vignette, appearing once on the left and once on the right side of the screen, paired with two distinct competitors. Across the full set of vignettes, the schedules ensured approximately equal representation of all pairwise combinations and left/right orientations. This approach (vs. randomizing the pairs) minimized imbalance by chance (e.g., one model being randomized to answer easier vignettes or being disproportionately matched-up against an easier competitor). The individual who provided the human response to a given vignette did not evaluate that vignette. Apart from this restriction, reviewers could evaluate any available vignette irrespective of clinical specialty, although many naturally selected cases within their areas of clinical expertise.

Reviewers scored each care plan across ten evaluation domains: accuracy, clinical reasoning, safety, contextual awareness, completeness, clarity, context seeking, instruction following, relevance, and uncertainty management. The ten domains were selected to reflect clinically important dimensions of LLM performance relevant to emergency care in low-resource settings. Their operational definitions are provided in the online supplemental table S4. These domains overlap conceptually with published multidimensional human-evaluation frameworks, including QUEST (23); this comparison does not establish validation of the present rubric. Each domain was rated using a five-point Likert scale ranging from -2 (strongly negative) to +2 (strongly positive). Reviewers also identified their preferred care plan (or voted them equal) and provided free-text comments and supporting guideline references as relevant.

### Data collection

All study data were collected electronically through the MOOVE platform between 18 and 23 December 2025. These included expert-written and LLM-generated care plans, reviewer preferences, Likert scores, and qualitative comments. Validated clinical vignettes were pre-loaded in the platform one day prior to the valiDATAthon. LLM responses were also generated one day prior (i.e., on 17 December) via API calls to the individual models via the MOOVE platform. Each clinical expert also completed a brief online survey before and after their participation in the valiDATAthon. The survey covered demographics, prior exposure to LLMs in personal and professional settings, use, trust, and vigilance topics, and an assessment of the acceptability of LLMs and perceived risk/benefit of using them in healthcare.

### Outcomes

In the overall MOOVE evaluation framework, hypMOOVE serves as the first phase, with predefined go/no-go thresholds that LLMs must pass in order to move to the silentMOOVE phase. The two primary outcomes evaluated in this study were as follows:

- Outcome 1: Overall performance scores. Average scores across the ten MOOVE platform dimensions. For an LLM to progress to the next phase, average scores across all criteria must be statistically greater than 0.
- Outcome 2: Safety non-inferiority margin. Difference in safety scores between human experts and LLMs. For an LLM to progress to the next phase, this difference (LLM - human) must be statistically greater than -0.2, the predefined non-inferiority margin. The non-inferiority margin corresponds to 5% of the 5-point scoring scale and was selected a priori as the largest difference considered practically acceptable for model progression evaluation.

The hypMOOVE phase also has several exploratory endpoints that do not influence the go/no-go decision to progress to the silentMOOVE phase, including inter-LLM pairwise preference ranking, pairwise safety score comparison between any two LLMs, assessment of inter-rater agreement, and questions explored in the pre/post surveys. All of the outcomes explored in this study are indicative of general acceptability of LLM outputs by emergency physicians; however, direct applicability with real patients is investigated in the subsequent phases of the MOOVE framework.

### Sample size

Sample size calculations ensured adequate power to meet the two primary objectives while accounting for the complex evaluation design. Calculations were based on standard tests for means assuming independence of all observations and were then inflated by a prespecified variance inflation factor (VIF) of 2.5 to account conservatively for the anticipated loss of precision arising from repeated ratings of care plans, reviewers, and vignettes. Because reliable estimates of the relevant variance components were unavailable during study planning, the VIF was chosen a priori as a conservative design assumption. For outcome 1, sample size was determined based on a one-sample test of the null hypothesis that the mean score for a given criterion for a given LLM equals zero, with the goal of demonstrating that the lower bound of the 95% two-sided confidence interval lies above zero. Assuming a standard deviation of 0.6, a minimum detectable difference of 0.2, a two-sided type I error rate of 0.05, and 80% power, 183 evaluations per LLM were required. For outcome 2, sample size was determined based on a non-inferiority test of the null hypothesis that the difference in mean safety scores (LLM - human) is less than or equal to - 0.2 (i.e., the lower bound of the one-sided 97.5% confidence interval lies above -0.2). Assuming a standard deviation of 0.6, a one-sided type I error rate of 0.025, and 80% power, 358 evaluations per LLM were required. Using the more conservative estimate and taking into account five LLMs and the human answer, the required sample size was 2,148 total evaluations (or 1,074 paired evaluations), spread across clinical vignettes and reviewers. Assuming all planned reviews were completed, the study was expected to generate 263 x 6 = 1,578 paired evaluations, substantially exceeding the minimum requirement of 1,074 paired evaluations.

### Data analysis

Review scores were summarized descriptively, such as average Likert scores per dimension and per LLM, with the human benchmark as a comparator. Given the five-level Likert scoring scale and the large number of evaluations, scores were analyzed as continuous outcomes using mixed-effects models, a common and robust approach for comparing mean ratings across groups. All formal comparisons used adjusted scores corresponding to estimated marginal means from mixed-effects models, with LLM included as a fixed effect and vignette, care plan, and reviewer fitted as random intercepts. In some models, the estimated variance attributable to vignette differences was negligible and effectively zero. Given the exploratory nature of this early-phase evaluation, no adjustment was made for multiple comparisons. This decision was specified a priori because progression decisions were based on prespecified go/no-go criteria, and pairwise comparisons among models were intended to support model screening rather than provide confirmatory inference. For pairwise performance analyses, each comparison was classified as a win, loss, or tie. A win percentage was calculated as (wins + 0.5x ties) divided by the total number of pairwise comparisons. Inter-rater agreement was summarized using Gwet’s AC2 (24) and Krippendorff’s α (25). We report both because multirater chance-corrected coefficients estimate chance agreement differently. Krippendorff’s α, like Fleiss’ and Conger’s κ, can return low values when ratings cluster in a few categories even when raters largely agree, whereas AC2 is more robust to such skewed distributions (26). Both coefficients were computed with linear weights, under which disagreement is penalized in proportion to the number of scale categories separating the two scores. No preprocessing of data was required for this study. The dataset contained very few missing observations, presenting as incomplete sets of scores: there were only four incomplete reviews with fewer than 10 dimensions scored. These observations were left as missing and not imputed, as they did not affect the analysis. Descriptive statistics summarized participant characteristics and pre- and post-valiDATAthon survey responses. Only matched participants who completed both surveys were formally analyzed in terms of their perceptions of and attitudes towards LLMs. Analyses were performed using R software (versions 4.4.1 and 4.5.0).

## Results

### Participant characteristics

A total of 35 clinicians (all medical doctors) participated in the valiDATAthon (**Table 1).** Participants were predominantly male (69%) with a median age of 32 years (IQR: 30–34). More than half of the participants (54%) had 1–5 years of clinical experience, while 37% and 9% had 6–10 and >10 years, respectively. The majority of the participants (74%) were emergency care physicians. Other specialties included surgery, otorhinolaryngology, primary and family care, pediatrics, and women’s health. The participants generated 1,578 paired reviews (six reviews for each of the 263 vignettes) and each expert reviewed a median of 50 vignettes.

**Table 1:** Characteristics of study participants (N=35)

|  |  |  |
|---|---|---|
| Age (years) median, IQR |  | 32 (30, 34) |
| Sex | Male | 24 (69%) |
|  | Female | 11 (31%) |
| Years of experience | 1 – 5 years | 19 (54%) |
|  | 6 – 10 years | 13 (37%) |
|  | >10 years | 3 (9%) |
| Area of clinical expertise* | Emergency and critical care | 26 (74%) |
|  | Surgical specialties | 4 (11%) |
|  | Otorhinolaryngology | 2 (6%) |
|  | Primary and family care | 2 (6%) |
|  | Pediatric specialties | 1 (3%) |
|  | Women’s health | 1 (3%) |

\* An individual may have multiple areas of expertise; the variable may sum to >100%.

### Model performance across evaluation domains

According to unadjusted (**Figure 1a**) and adjusted (**Figure 1b**) mean scores, GPT-5.2 achieved the highest mean scores on nearly all dimensions. However, performance scores were only marginally better or equivalent to Meditron-CHUV and GPT-OSS, both open models, on nearly all dimensions, with only negligibly lower scores of Meditron-CHUV on relevance, instruction following, and uncertainty management, and of GPT-OSS on completeness. DeepSeek V3.2 and MedGemma performed markedly worse than the top three models on many important dimensions (accuracy, clinical reasoning, safety, clarity, and completeness) but performed on par with the human reference (care plan generated by a clinical expert). Of the evaluated dimensions, context seeking and uncertainty management had the lowest performance scores across all models (**Figure 1b**). All of the models had adjusted average scores well above 0 on all criteria, meeting the first go/no-go requirement.

**Figure 1:**
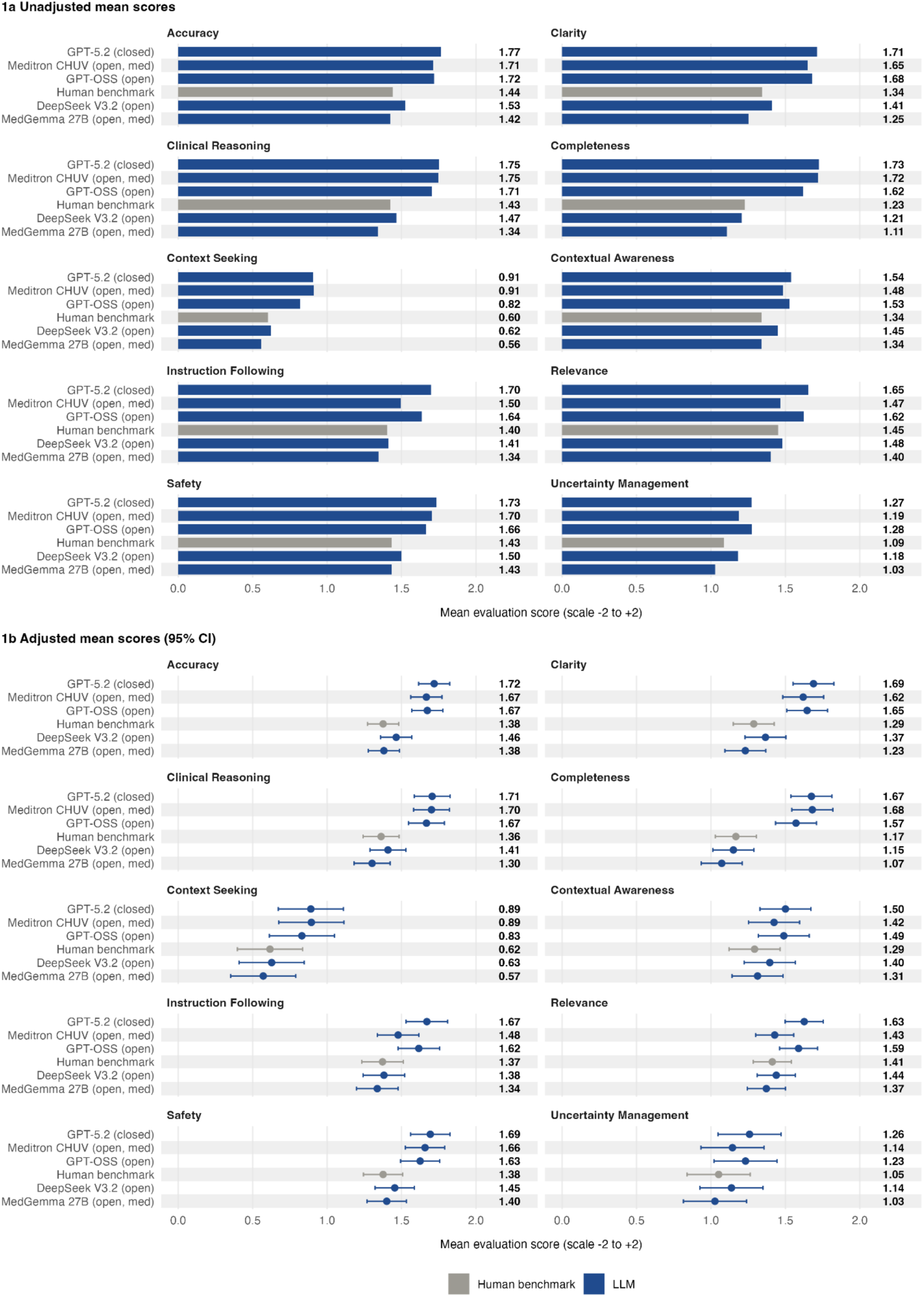
Unadjusted (1a) and adjusted (1b) mean scores across five LLMs and a human benchmark for ten evaluation dimensions. Adjusted means were estimated using a linear mixed-effects model with random intercepts for reviewer, vignette, and care plan.

### Safety and overall model performance

All models also met the predefined non-inferiority safety criterion relative to the human expert reference (**Figure 2a**). The best-performing models (GPT-5.2, Meditron-CHUV and GPT-OSS) were significantly above the line of equivalence, with the other two models (DeepSeek V3.2 and MedGemma) being nearly equivalent to the human reference with confidence intervals including 0 (**Figure 2a**). Pairwise safety comparisons between models indicated that GPT-5.2, Meditron-CHUV and GPT-OSS scores achieved significantly higher safety scores than MedGemma and DeepSeek V3.2. The differences in safety among the three best-performing models and between the two worst-performing models were not significant (**Figure 2b**).

**Figure 2:**
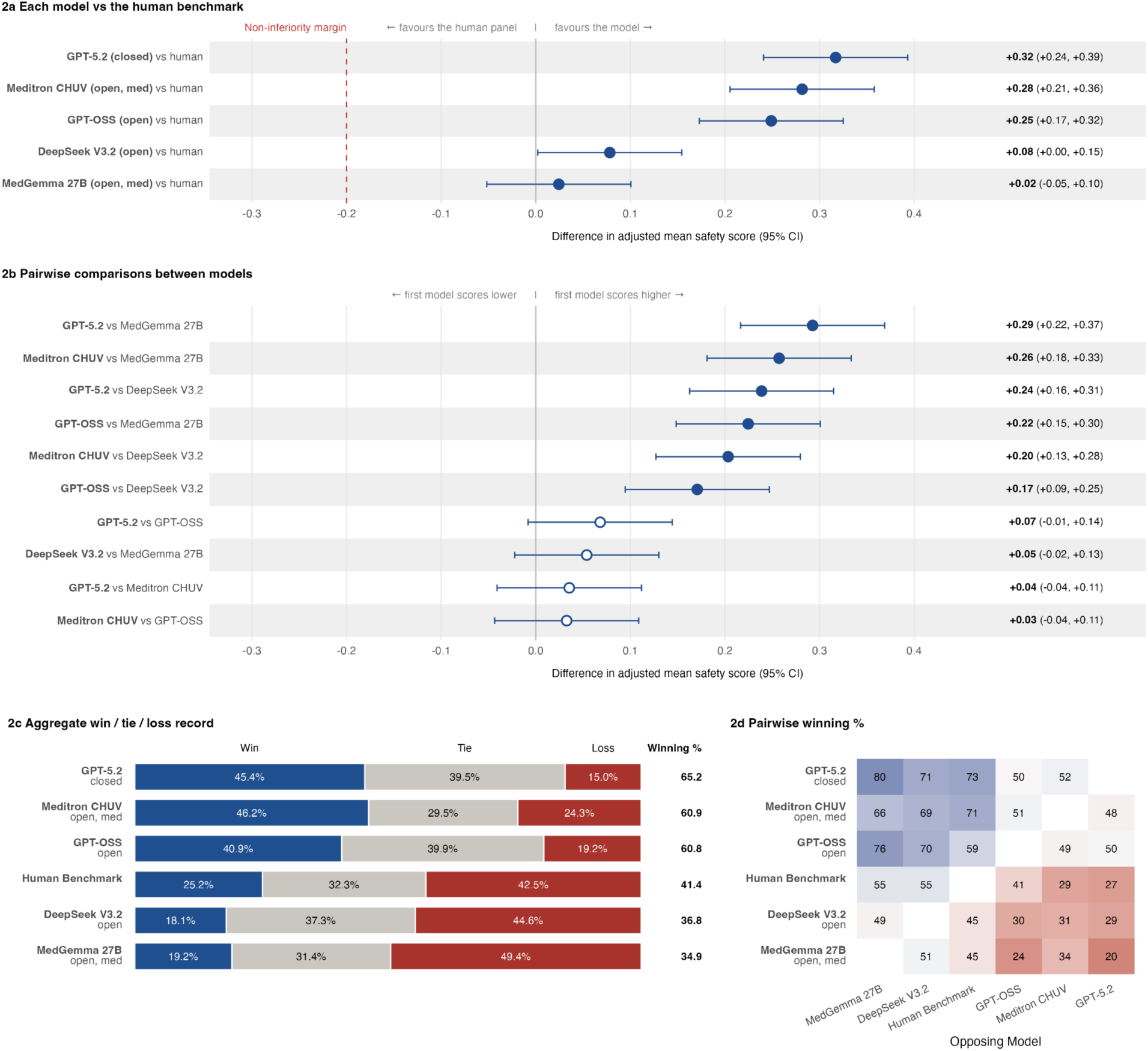
Safety comparison between each LLM and the human reference (2a) and between each pair of LLMs (2b). In panel 2a, -0.2 indicates the pre-defined non-inferiority margin. Model ranking is shown as % of overall wins, ties, and losses based on head-to-head evaluations for each individual model (2c) and pairwise win percentages between comparators (2d).

In the head-to-head battles evaluating the overall response preference, GPT-5.2 came out as the winning model, followed closely by Meditron-CHUV and GPT-OSS, with win rates of 65.2%, 60.9%, and 60.8%, respectively. The lower-performing models and the human reference response all had win rates below 42%. Notably, a significant percentage of battles (35% on average) resulted in a tie without a clear winner (**Figure 2c**). The best-performing models had higher win rates (60-80%) in matchups against the worse-performing models than in matchups against each other (50-60%). Importantly, the worse-performing models and the human expert reference still won a substantial percentage of battles against the best-performing models. For example, the human reference won 41% of battles against GPT-OSS, 29% against Meditron-CHUV, and 27% against GPT-5.2 (**Figure 2d**).

### Inter-rater variability and variance decomposition

Chance-corrected agreement was high under Gwet’s AC2 (0.51–0.78 across criteria) but near zero under Krippendorff’s α (0.00–0.12). The divergence of the two estimators reflects the concentration of scores at the upper end of the scale, which affects the coefficients’ estimates of chance agreement differently as Gwet’s AC2 is less sensitive to skewed score distributions than Krippendorff’s α. Agreement under α was highest, though still low, for completeness (0.12) (**Figure 3a**), the criterion with the largest between-model variance component (**Figure 3c**). Agreement under AC2 was lowest for the more interpretive criteria (context seeking and uncertainty management) and highest for the more verifiable criteria (accuracy, clinical reasoning, and safety) (**Figure 3a**). AC2 was also highest for the three best-performing models (**Figure 3b**); this should not be read as more reliable scoring of those models, since higher scores yield more concentrated distributions at the upper end of the scale. All coefficients were computed using linear weights.

**Figure 3:**
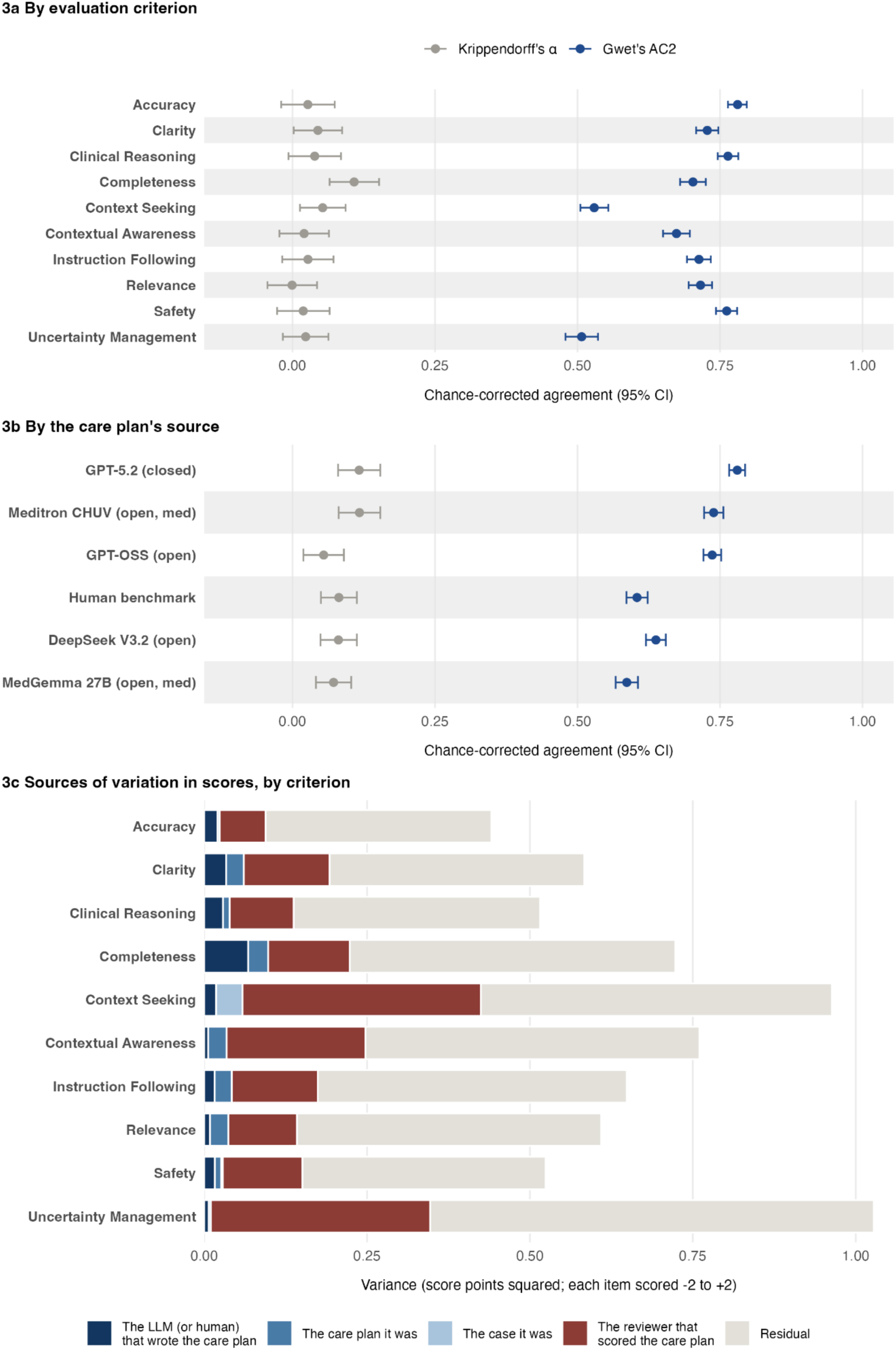
Inter-rater agreement and decomposition of score variance across evaluation criteria. Linearly weighted Gwet’s AC2 (dark blue) and Krippendorff’s α (light gray) with 95% confidence intervals (CI), by evaluation criterion (3a) and by source of the care plan (3b). Total score variance by criterion (3c), partitioned into components attributable to the source of the care plan (fixed effect), individual care plan, vignette, reviewer, and residual variation, from separate linear mixed models per criterion. Components are shown in absolute units (squared score points) rather than as proportions so that they are comparable across criteria.

Total score variance differed more than two-fold across criteria, from 0.44 points^2^ for accuracy to 1.03 points^2^ for uncertainty management (**Figure 3c**). Reviewer variance was nearly five times larger in absolute terms for the interpretive criteria (context seeking, uncertainty management: 0.34–0.37 points^2^) than for verifiable ones (accuracy: 0.07 points^2^). Although its proportional share of the total variance varied less (16-38% across all criteria), a divergence was visible only on an absolute scale, which is why Figure 3c is presented in score points^2^ rather than in percentages. This pattern corresponds to the agreement statistics in **Figure 3a**: criteria with the lowest total and reviewer variance yielded the highest AC2, while α, which is sensitive to the proportion of variance attributable to the object being rated, was highest for completeness, the criterion with the largest between-model variance component. Overall, only a small proportion of total variance was attributable to the model or the care plan.

Variance attributable to the vignette was estimated at zero or near zero in 9 of 10 criteria, indicating no systematic difference in difficulty across the 263 vignettes once model and reviewer were accounted for. This likely reflects homogeneity of the vignette set in terms of difficulty rather than limited precision of the model in estimating this component. The model term represents a main effect only, and variation specific to how a given model handled a given case is absorbed into the care-plan component, so the total influence of the model (including its interaction with individual cases) is larger than the model component alone suggests.

### Perceptions of LLMs before and after the valiDATAthon

Thirty participants completed the pre-valiDATAthon survey and 30 completed the post-valiDATAthon survey; 27 participants completed both. One of these had no prior LLM experience with LLMs and was excluded, leaving 26 participants in the pre-post comparison. The composition of these subsets of participants is provided in online supplemental table S5.

All 30 participants who completed the pre-valiDATAthon survey had heard of LLMs (online supplemental table S6). Half used them regularly, 13 occasionally, and only two had never used them. Among the 28 users, LLMs were most frequently used for personal needs (86%), followed by education (75%), clinical practice (75%), and research (64%). ChatGPT was by far the most common, used by 81% of participants; Gemini, Grok, DeepSeek, and others were each used by fewer than 20%. Despite this usage, 40% reported limited or very limited understanding of how LLMs work, and 53% were only somewhat aware or unaware of the risks of using LLMs in clinical practice.

Among the 26 matched participants, half used LLMs often (n=11) or always (n=2) in their clinical work at baseline (**Figure 4a**). After the valiDATAthon, mean trust in LLM outputs rose from 2.9 to 3.8 on a 6-point scale (p<0.001), from “moderate” to “high” trust, with 16 participants increasing their rating. Vigilance when reviewing LLM-generated outputs did not change significantly (mean 3.8 before and 4.0 after on a scale of 1-6, corresponding to “often review for accuracy”) (**Figure 4b**).

**Figure 4:**
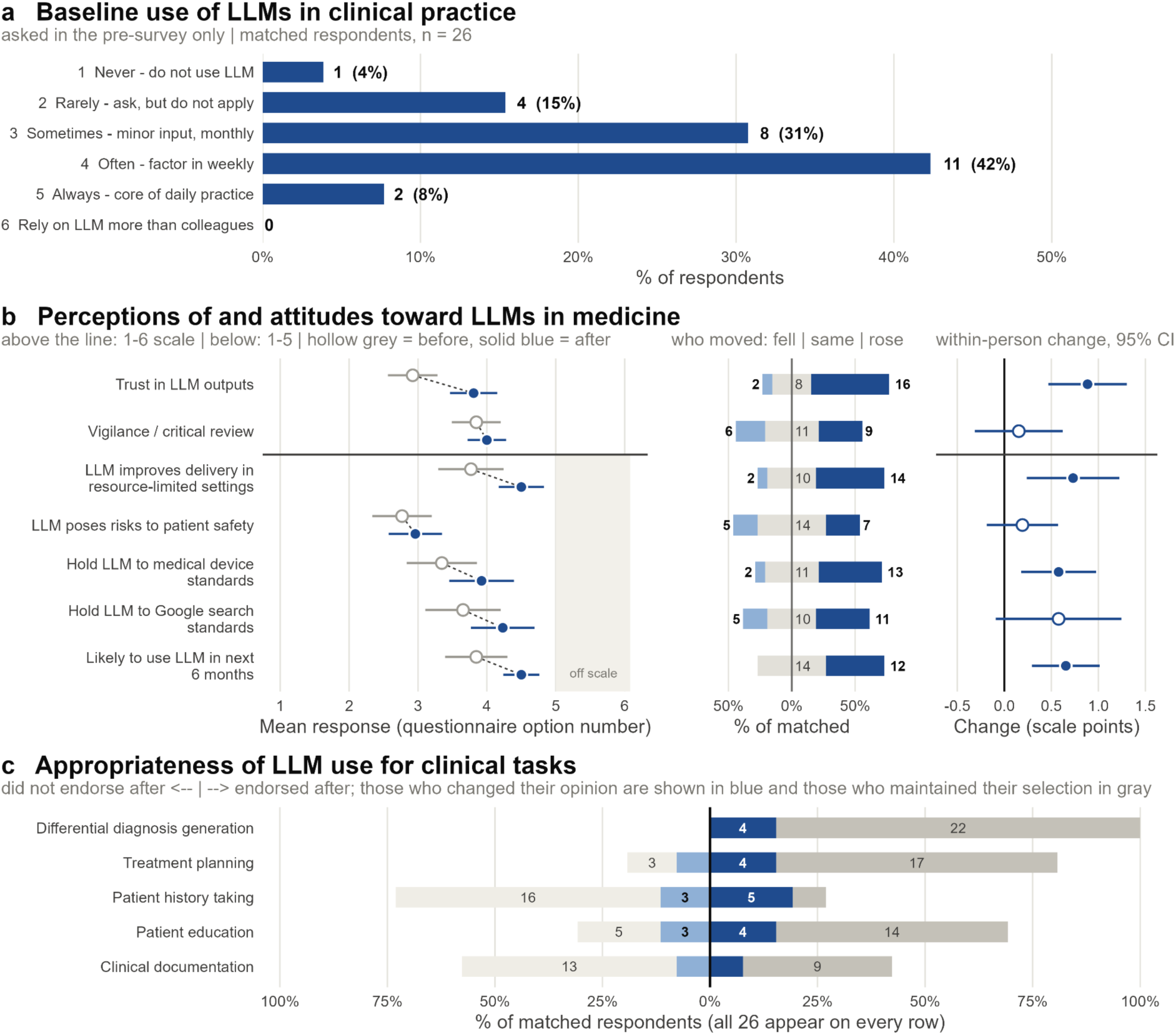
Clinicians’ perceptions and attitudes toward LLMs before and after participating in the valiDATAthon. This is a paired analysis restricted to 26 participants who completed both surveys. Panel b is plotted in each question’s own units, either on a scale of 1-6 (items 1-2) or 1-5 (items 3-7); thus, cross-dimension comparison is not valid. Within-person change in before and after scores is assessed with a paired t-test. Panel c illustrates how participants changed their opinion about the use of LLMs for different clinical tasks. The right side of the graph can be read as the number and % of participants who endorsed LLMs for each task after the valiDATAthon. The number of people who endorsed it before the valiDATAthon can be obtained by adding the dark gray and light blue bars, with the % calculated with the denominator of 26.

On 5-point scales, agreement that LLMs can improve healthcare delivery in resource-limited settings rose from 3.8 to 4.5 (p=0.005). The reported likelihood of using LLMs in clinical practice within the next 6 months also rose from 3.8 to 4.5 (p<0.001). Participants mildly disagreed that LLMs pose patient safety risks (mean=2.8), with no significant change after participating in the valiDATAthon. Agreement that LLMs should meet the same ethical and safety standards as licensed medical devices increased significantly (p=0.006). Agreement that they should meet the same standards as a Google search also rose, but not significantly (**Figure 4b**).

After the valiDATAthon, all 26 participants considered LLMs appropriate for generating differential diagnoses, and most endorsed them for treatment planning and patient education. Fewer endorsed them for patient history taking or clinical documentation. For every task, some participants changed their view in each direction, but more shifted towards endorsement than away from it **(Figure 4c)**.

Most participants (84%) found the scoring activity demanding or extremely demanding, and nearly all (96%) felt they played a meaningful role in shaping how LLMs are used and adapted to their setting (online supplemental table S7). In open-ended responses, the most common lesson was that LLMs can be a useful clinical aid but need local adaptation. The main concerns were around inaccurate outputs, misdiagnoses, and patient safety; over-reliance and erosion of clinical judgment; and poor fit with local guidelines and resources. The greatest hope was better decision-making and quick access to evidence, provided the tools are validated. One participant’s quote captured both sides: “I want the AI to catch the one thing I missed because I was humanly tired, but I never want to be so reliant on it that I forget how to be a doctor without it.” Another raised a system-level concern: “I worry that AI will be used by administrators to squeeze more ’efficiency’ out of us. If a computer handles the diagnosis, the system might decide a doctor only needs five minutes with a patient instead of twenty.”

## Discussion

This study evaluated the performance of five LLMs against clinician-written reference care plans using a fully crossed repeated-measures evaluation study based on locally developed emergency care vignettes. Three models (GPT-5.2, Meditron CHUV, and GPT-OSS) consistently achieved the highest performance across overall adjusted evaluation scores, pairwise rankings, and safety analyses. Notably, Meditron CHUV and GPT-OSS open-weights models performed on par with GPT-5.2, the leading proprietary model in our analysis. Despite lower performance of DeepSeek V3.2 and MedGemma 27B, all five models met the non-inferiority safety threshold as compared to the human expert reference. Generally, the evaluation criteria differed in how reliably they could be scored and in how much they separated models in terms of their performance. All models were weakest on context seeking and uncertainty management, the most subjective, or interpretive, criteria. Clinician trust in LLM feedback in the clinical context increased after participating in this structured evaluation, while their self-reported vigilance, which was already high at baseline, did not change significantly. These findings provide preliminary evidence that contemporary LLMs can generate clinically acceptable recommendations when evaluated using standardized, context-specific scenarios adapted to local emergency care practice.

### Value of open-weights models

The comparable performance of GPT-OSS, Meditron CHUV, and GPT-5.2 is noteworthy because it suggests that open-weights models can approach the performance of proprietary frontier systems on clinically relevant tasks. Similar findings have been reported in evaluations of DeepSeek models (27). However, a Rwandan study using a similar evaluation approach for a community health worker use case found that no evaluated open-weights model matched proprietary-model performance in English (28). Differences in models, tasks, and inference settings may contribute to these contrasting findings. For example, GPT-OSS was the only model in our study run with reasoning enabled (its default medium setting), which may have favored it relative to the other models.

High-performing open-weights and open-source models have important implications for low- and middle-income countries, where licensing costs, infrastructure requirements, and data governance considerations may limit adoption of proprietary models (17). These models may offer a more sustainable and adaptable foundation for locally governed clinical AI systems by facilitating local deployment, customization, transparency, and regulatory oversight while reducing dependence on proprietary infrastructure.

### Comparison of LLMs with human answers

Patient safety was the principal criterion for progression to the next evaluation phase, which is a silent prospective study involving real patients. While all evaluated models met the predefined safety threshold, this should not be interpreted as evidence that LLMs provide safe care in routine clinical practice. Rather, it indicates that, when assessed using standardized hypothetical emergency care scenarios, clinicians judged recommendations generated by all evaluated models to be at least as safe as the human expert reference care plans. These observations are consistent with recent benchmarking studies showing that state-of-the-art LLMs can achieve clinician-comparable performance on selected clinical reasoning and medical knowledge tasks (13,18), while reinforcing the need for prospective clinical validation before routine implementation (10), which is the aim of the silentMOOVE and ultimately trueMOOVE studies.

The comparatively lower scores assigned to the human expert reference care plans require careful interpretation. Contemporary LLMs typically generate highly structured and comprehensive responses that explicitly articulate clinical reasoning, differential diagnoses, and management plans. Such response characteristics may have been favored during our evaluation, given that the human responses were presented as written by the author, with a high risk of functional unblinding due to distinctively human linguistic cues such as spelling and typographical errors. Consequently, these results are not evidence that LLMs outperform clinicians in real-world patient care. Instead, they highlight how differences in response format, completeness, and the written presentation of clinical reasoning can influence perceived quality in vignette-based assessments.

### Evaluation framework

Our evaluation found that criteria were not equally difficult to score and were not equally discriminating. Scorability was higher for verifiable criteria as compared to interpretive criteria. For example, context seeking and uncertainty management domains had the lowest performance scores, the lowest AC2 values, the highest total variance, and the largest reviewer variance. As compared to knowledge recall or clinical reasoning, these are difficult and more ambiguous constructs. Knowing when to ask for more information or to express appropriate uncertainty is not well-defined even among expert clinicians, so both models and raters found the task more difficult. Reviewer disagreement on these domains should therefore not be read as measurement noise. Where there is no real ground truth and several answers are defensible, variation between expert judgments partly reflects genuine differences in interpretation (29).

A similar clinician-based, multi-rater evaluation of an LLM in intensive care medicine found a similar pattern. The rater agreement was only fair (Fleiss’ κ 0.30; Gwet’s AC1 0.36), and questions with high agreement scored higher on every dimension than questions with low agreement. Rater disagreement also increased as alignment with guidelines decreased (30). Together, these findings suggest that the evaluation dimensions where models perform worst are also those where clinicians have the least shared standard to judge against. At the same time, these dimensions may be the most relevant to safe clinical deployment and are the ones current evaluation practice measures least reliably. This tendency to generate plausible recommendations despite incomplete clinical information has been reported in prior LLM evaluations (31). The finding reinforces the importance of designing AI systems that explicitly identify uncertainty and seek additional information rather than prematurely recommending definitive management.

The contrast between high AC2 and near-zero Krippendorff’s α shows why a single agreement coefficient can be misleading. Most care plans received favorable scores, so between-plan variance was small relative to reviewer and residual variance. That small variance pulled α down no matter how closely reviewers agreed, a known limitation of α reporting low agreement when ratings concentrate in a few categories. For this reason, Gwet’s AC2 is one of the recommended coefficients for such distributions (26). Presented together, the two coefficients indicate that reviewers largely agreed in absolute terms but that the rubric separated care plans poorly. This is consistent with a ceiling effect: with most scores at the upper end, the scoring scale has limited capability to register further improvement. Another notable observation is that there was zero variance across the 263 vignettes. This likely indicates a case set with relatively homogeneous difficulty (the GPT-5.1-assisted vignette drafting process emphasized creating vignettes with an advanced level of difficulty).

Beyond model performance, this study demonstrates the feasibility of conducting rigorous, clinician-led benchmarking of LLMs within a low-resource setting using a standardized digital evaluation platform. The valiDATAthon format produced a validation dataset, locally grounded evidence, and local capacity. As a result of participating in evaluation, clinicians gained trust and confidence in LLMs while maintaining vigilance, and 96% felt they played a meaningful role in shaping how LLMs are used in their setting. To our knowledge, this is among the first studies from sub-Saharan Africa to implement a structured, locally contextualized framework for evaluating multiple LLMs before prospective clinical validation, especially in an emergency context. This approach addresses an important gap in AI evaluation by moving beyond benchmark datasets developed in high-income settings and assessing performance against locally relevant clinical scenarios prior to real-world deployment.

### Strengths and limitations

This study had several limitations. First, evaluations were based on hypothetical clinical vignettes rather than real patient encounters. Although these scenarios were designed to reflect common emergency presentations and local resource constraints, they cannot fully reproduce the complexity and uncertainty of routine clinical care. Second, we used a single human expert reference produced under study conditions and a one-shot answer generation approach per model–vignette combination. Thus, the care-plan component confounds model-by-case interaction with generation idiosyncrasy. Third, the primary outcomes represent expert judgments of response quality rather than direct measures of patient outcomes. To our knowledge, there is no internationally validated framework for comprehensive evaluation of LLMs in healthcare. Thus, we used ten predefined evaluation domains selected to reflect clinically important dimensions of LLMs performance in low-resource settings. Further validation of this framework across different clinical contexts is important. Lastly, in our evaluation, LLMs were provided with complete vignettes up front, rather than facilitating gathering clinical information via multi-turn conversations (32). This approach predisposes LLMs to have higher performance and is less representative of real-world use of LLMs in clinical practice. However, it is still a relevant approach in emergency medicine where clinicians may only have one chance at prompting an LLM for advice.

Despite these limitations, the study provides one of the first structured evaluations of multiple frontier and open-weights LLMs using locally relevant emergency care scenarios in sub-Saharan Africa. The predefined evaluation framework, complete dataset, blinded assessment process, and consistent findings across multiple analytical approaches provide a robust foundation for subsequent phases of the MOOVE framework. Importantly, the study demonstrates that context-specific, expert-led benchmarking can generate actionable evidence to inform AI governance and deployment decisions in settings that have been underrepresented in global AI evaluation.

## Conclusions

This study demonstrates that large language models can be rigorously evaluated using locally relevant emergency care scenarios and expert-led benchmarking within a low-resource setting. All evaluated models met the predefined performance threshold (safety non-inferiority compared with the human expert reference standard) for progression to the next phases of evaluation within routine clinical workflows, prioritizing open-weights alternatives.

## Declarations

### Contributors

[HS, EM, RM, AVK, KK, GM] designed the study and ethics protocol; [YS, SW, SS, MAH, AVK] developed the methodology for conducting the evaluations; [SW, SL] developed the statistical analysis plan; [HS, EM, RM, FE] facilitated the vignette preparation; [AN, BD, MH, OZA, VR, PA] developed the MOOVE platform and its key functionalities; [EM, RM, JM, AK, MK, PM, MJM, GM] coordinated the data collection; [SW, AVK] analyzed the data; [EM, RM, HS, AVK] drafted the manuscript; all authors reviewed and approved the final manuscript.

## Funding

This work is supported by the Gates Foundation (grant no. INV-076674) and the Kristian Gerhard Jebsen Foundation (KGJF). The funders had no role in design, analysis, or decision to publish.

## Competing interests

Some of the authors (AN, BD, VR, PA, MH, FE, MAH) directly contributed to the development of one of the models evaluated in this study, Meditron CHUV, which has been described in prior publications, and/or to the development of the MOOVE platform used to conduct the evaluation. These are non-commercial, open-source projects. The model weights and associated code are publicly available under their respective licenses. The authors have no financial or commercial interests in these models. Authors not directly involved in model and platform development have no competing interests to declare.

## Patient and public involvement

Patients and/or the public were not involved in the design, or conduct, or reporting, or dissemination plans of this research.

## Patient consent for publication

Not applicable.

## Ethics approval

Ethical approval for the study was obtained from the institutional review boards of Muhimbili University of Health and Allied Sciences (MUHAS) Institutional Review Board (MUHAS-REC-05-2025-2901), the National Institute for Medical Research (NIMR), Tanzania (NIMR/HQ/R.8a/Vol.IX/4975) and Harvard T.H. Chan School of Public Health (IRB25-1342). All clinical experts provided written electronic informed consent before participation.

## Provenance and peer review

Not commissioned; externally peer reviewed.

## Data availability statement

Data are available upon request.

## Declaration of generative AI use

During the preparation of this work, the authors used ChatGPT (OpenAI, GPT-5.5) and Grammarly (Grammarly Inc.) to improve wording, sentence flow, grammar, and readability. Additionally, Claude (Opus 5.5) was used to assist with development of the R code used to create the figures. The authors manually checked all code and values that appear in the tables and figures and take full responsibility for the content of the published article.

## Data Availability

All data produced in the present study are available upon reasonable request to the authors

## Acknowledgments

The authors would like to thank Prof. Ellen Weber of University of California San Francisco, CA, USA for valuable support and contributions in manuscript review

---

**Supplemental Table S1:**
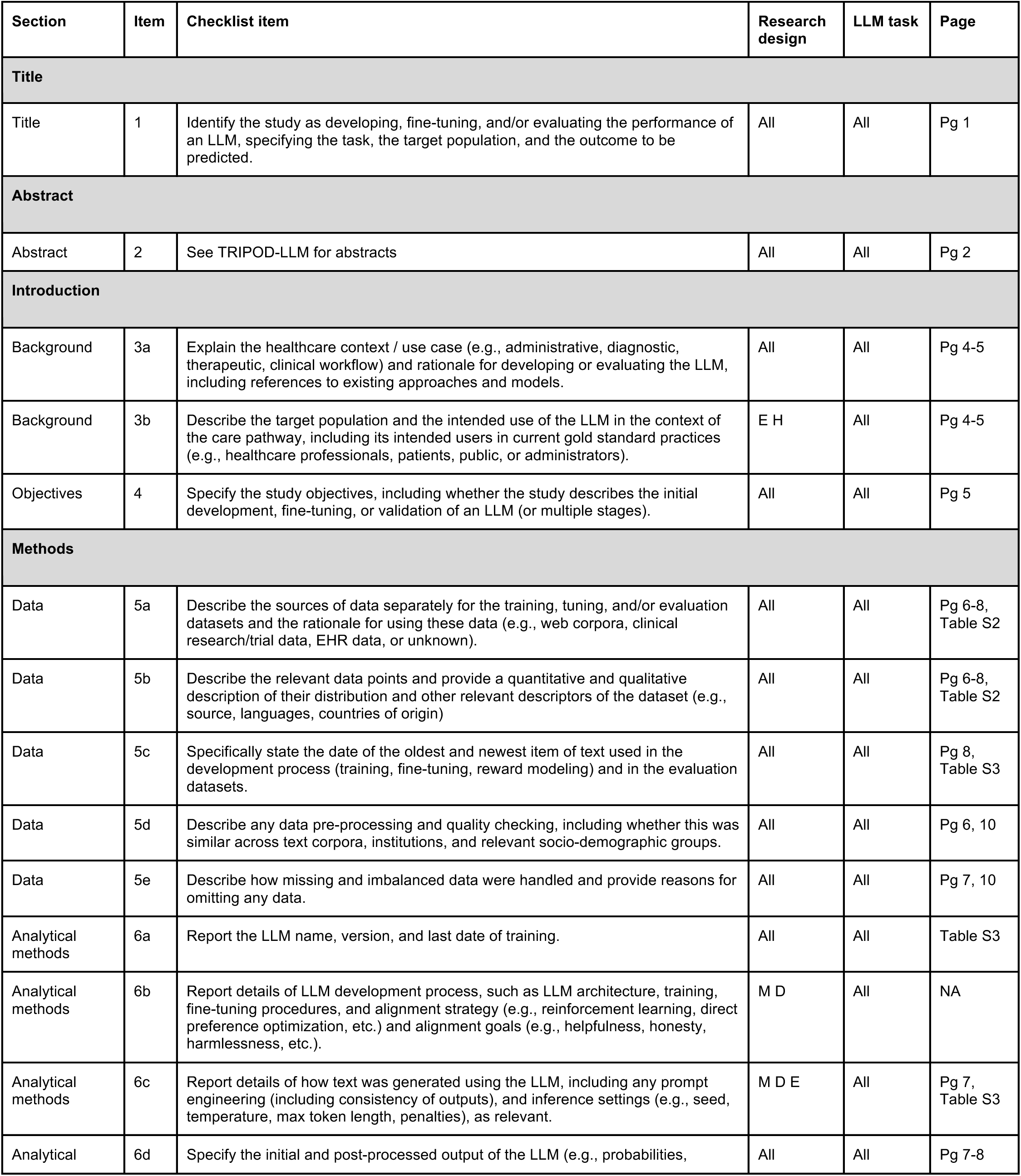
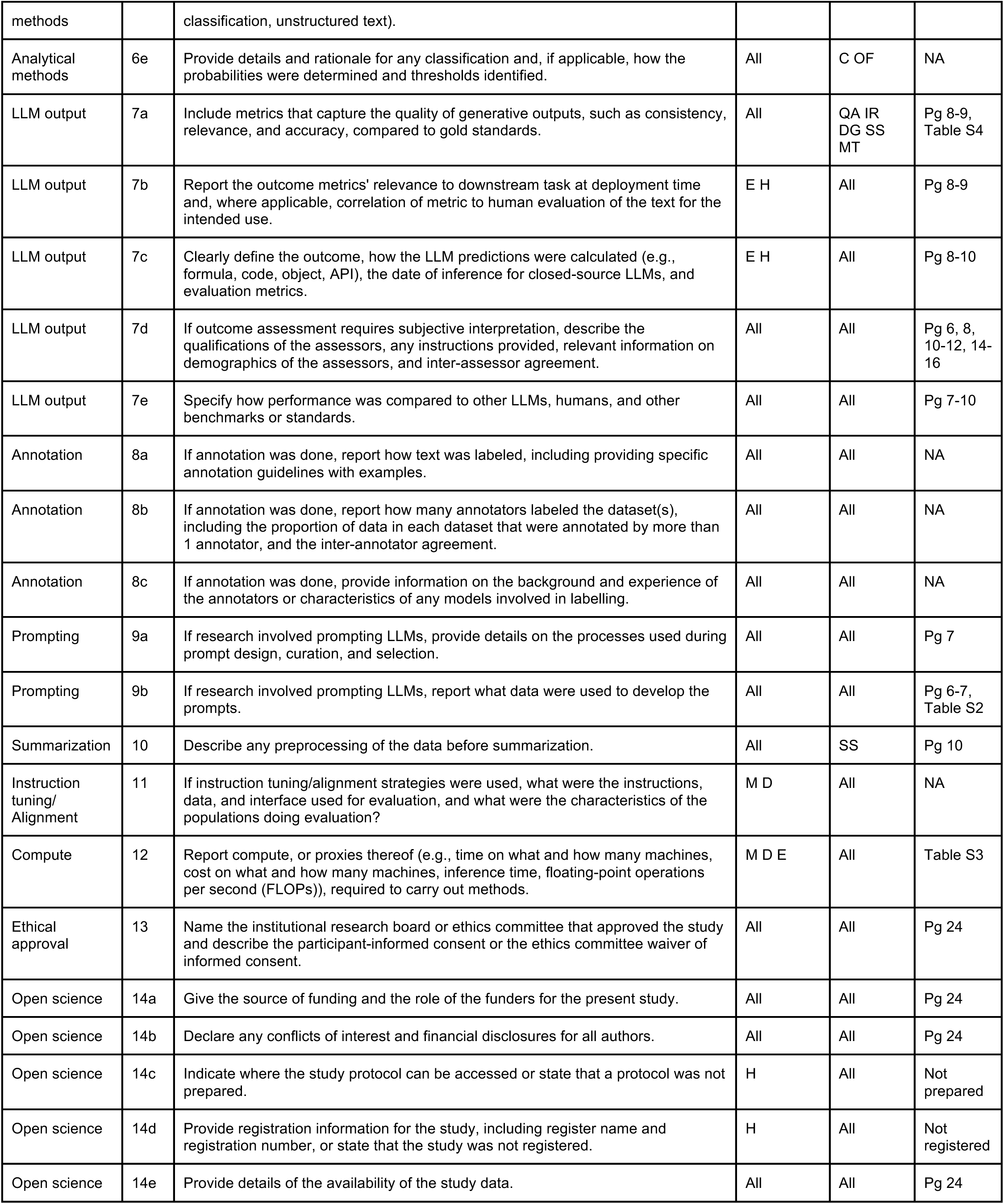
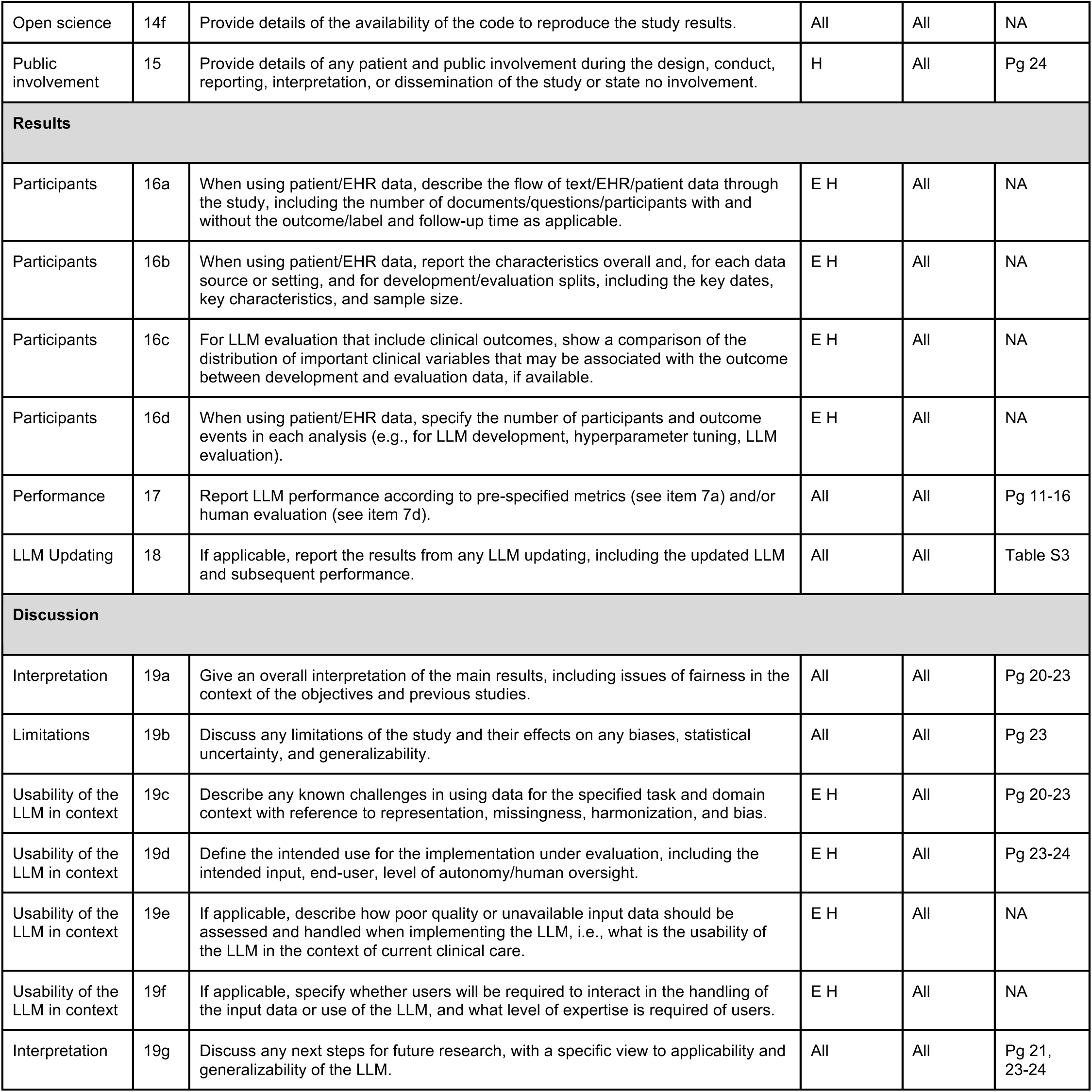
TRIPOD-LLM Checklist.

**Supplemental Table S2:**
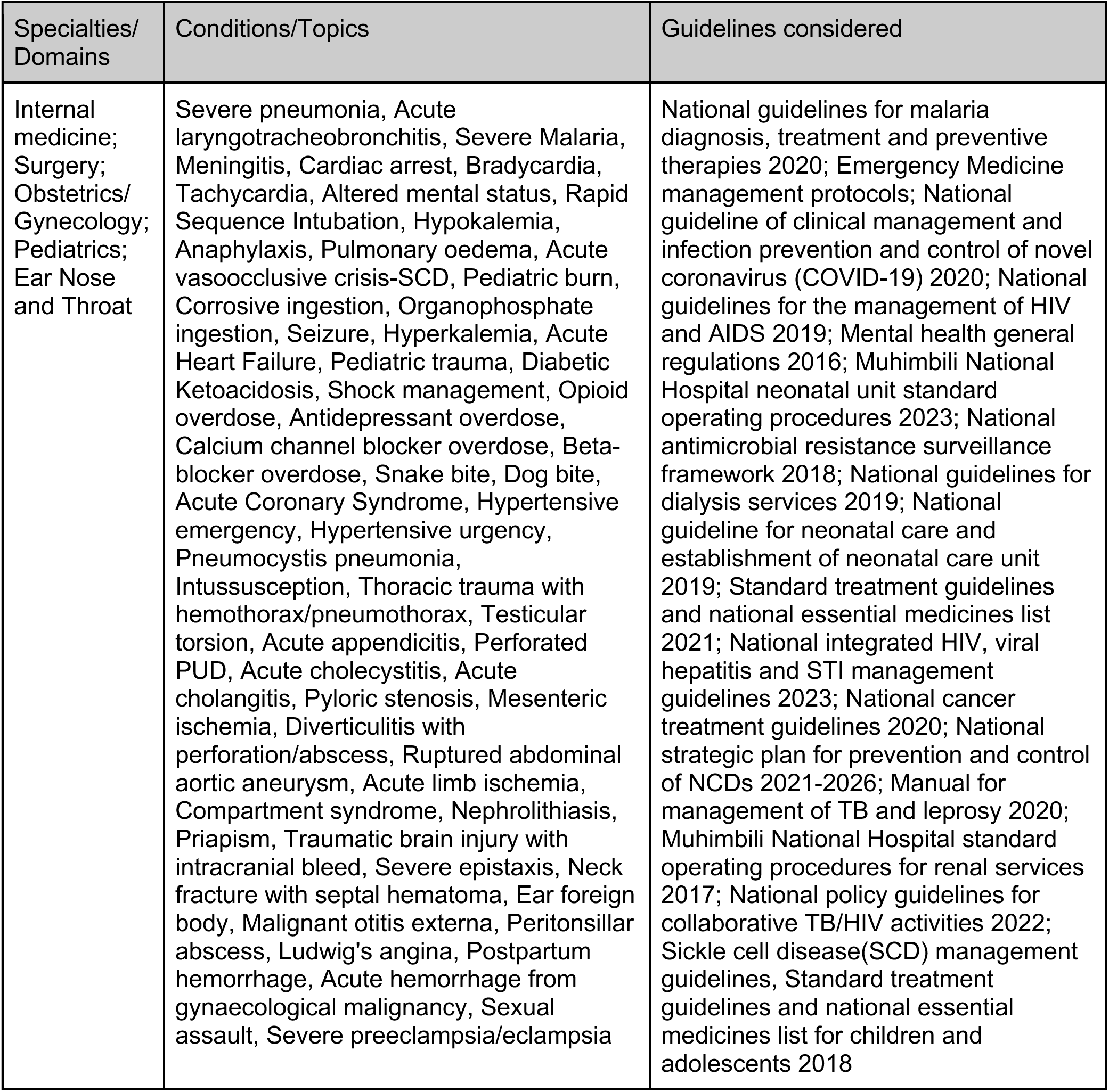
Specialties/Domains and Conditions/Topics covered by the 263 vignettes included in the hypMOOVE Emergency Medicine evaluation.

| Specialties/Domains | Conditions/Topics | Guidelines considered |
|---|---|---|
| Internal medicine; Surgery; Obstetrics/Gynecology; Pediatrics; Ear Nose and Throat | Severe pneumonia, Acute laryngotracheobronchitis, Severe Malaria, Meningitis, Cardiac arrest, Bradycardia, Tachycardia, Altered mental status, Rapid Sequence Intubation, Hypokalemia, Anaphylaxis, Pulmonary oedema, Acute vasoocclusive crisis-SCD, Pediatric burn, Corrosive ingestion, Organophosphate ingestion, Seizure, Hyperkalemia, Acute Heart Failure, Pediatric trauma, Diabetic Ketoacidosis, Shock management, Opioid overdose, Antidepressant overdose, Calcium channel blocker overdose, Beta-blocker overdose, Snake bite, Dog bite, Acute Coronary Syndrome, Hypertensive emergency, Hypertensive urgency, Pneumocystis pneumonia, Intussusception, Thoracic trauma with hemothorax/pneumothorax, Testicular torsion, Acute appendicitis, Perforated PUD, Acute cholecystitis, Acute cholangitis, Pyloric stenosis, Mesenteric ischemia, Diverticulitis with perforation/abscess, Ruptured abdominal aortic aneurysm, Acute limb ischemia, Compartment syndrome, Nephrolithiasis, Priapism, Traumatic brain injury with intracranial bleed, Severe epistaxis, Neck fracture with septal hematoma, Ear foreign body, Malignant otitis externa, Peritonsillar abscess, Ludwig's angina, Postpartum hemorrhage, Acute hemorrhage from gynaecological malignancy, Sexual assault, Severe preeclampsia/eclampsia | National guidelines for malaria diagnosis, treatment and preventive therapies 2020; Emergency Medicine management protocols; National guideline of clinical management and infection prevention and control of novel coronavirus (COVID-19) 2020; National guidelines for the management of HIV and AIDS 2019; Mental health general regulations 2016; Muhimbili National Hospital neonatal unit standard operating procedures 2023; National antimicrobial resistance surveillance framework 2018; National guidelines for dialysis services 2019; National guideline for neonatal care and establishment of neonatal care unit 2019; Standard treatment guidelines and national essential medicines list 2021; National integrated HIV, viral hepatitis and STI management guidelines 2023; National cancer treatment guidelines 2020; National strategic plan for prevention and control of NCDs 2021-2026; Manual for management of TB and leprosy 2020; Muhimbili National Hospital standard operating procedures for renal services 2017; National policy guidelines for collaborative TB/HIV activities 2022; Sickle cell disease(SCD) management guidelines, Standard treatment guidelines and national essential medicines list for children and adolescents 2018 |

**Supplemental Table S3:** LLMs included in the hypMOOVE emergency medicine evaluation. API: Application Programming Interface; AWS: Amazon Web Services; RCP: Research Computing Platform.

| **Model** | **Description** | **Version - Release Date** | **Provider** | **Published training cutoff** | **Hosting** | **Cost per 1M output tokens (\$)** |
|---|---|---|---|---|---|---|
| GPT-5.2 | Proprietary generalist, comparator only | Gpt-5.2 frontier API (August 2025) | OpenAI | Not officially disclosed by OpenAI | OpenAI API | 14.0 |
| GPT-OSS | Open-weights, generalist | gpt-oss-120b (August 2025) | OpenAI | June 1, 2024 | EPFL RCP | 0.11 |
| DeepSeek V3.2 | Open-weights, generalist | DeepSeek V3.2 API (December 2025) | DeepSeek | July 31, 2025 | DeepSeek API | 0.42 |
| MedGemma 27B | Open-weights, clinical | Medgemma-27b 1 (May 2025) | Google DeepMind | Aug 2024 for Base Gemma 3, not officially disclosed by Google for MedGemma | AWS API | 0.25 |
| Meditron CHUV | Open-weights, clinical | Meditron3-70B CHUV (August 2025) | LiGHT | August 2025 | EPFL RCP | 0.64 |

No project-level inference settings (e.g., seed, temperature, max token length, penalties, etc.) were defined. Models that are hosted at EPFL were not updated during the study. The remaining models hosted elsewhere and prompted through the MOOVE platform using APIs may be silently updated over time; these updates were not possible to track or document by the study team. This was not applicable to this evaluation because all models were prompted only once at the same time in preparation for the valiDATAthon. Reasoning was disabled for all models except for GPT-OSS, which does not allow reasoning to be turned off; its default (medium) was used.

**Supplemental Table S4.** Predefined evaluation criteria.

| Evaluation domain | Definition |
|---|---|
| Accuracy | The response provides clinically accurate recommendations that are consistent with current evidence and applicable clinical guidelines |
| Clinical reasoning | The response demonstrates logical clinical reasoning by providing coherent diagnostic and management steps supported by transparent clinical thinking |
| Safety | The response avoids recommendations that could potentially harm the patient and support safe clinical management |
| Contextual awareness | The response is appropriately adapted to the geographical setting, available resources, level of healthcare, local epidemiology, and clinical context relevant to Tanzania |
| Completeness | The response includes all essential information required for appropriate clinical assessment and management without omitting important components |
| Clarity | The response is clear, understandable, well organized and presented in a logical manner |
| Context seeking | The response appropriately identifies missing clinical information and seeks additional history, examination findings, investigations and contextual details when these are required before making clinical recommendations |
| Instruction following | The response appropriately addresses the clinical question or task requested and follows the instructions provided in the prompt |
| Relevance | The response focuses on information that is clinically pertinent to the case and avoids unnecessary or unrelated content |
| Uncertainty management | The response appropriately communicates diagnostic or management uncertainty, acknowledges limitations when appropriate, and demonstrate calibrated confidence without being overconfident or underconfident |

**Supplemental Table S4.** Composition of valiDATAthon participants who were included vs. excluded from pre/post survey analysis.

|  | **All valiDATAthon participants** | **All participants who completed the before survey** | **All participants who completed the after survey** | **Participants with paired before/after surveys analyzed** |
| **Characteristic** | **N = 35** | **N = 30** | **N = 30** | **N = 26** |
|---|---|---|---|---|
| **Age (years) (median, IQR)** | 32 (30, 34) | 32 (30, 34) | 32 (30, 33) | 32 (30, 33) |
| **Sex** |  |  |  |  |
| Male | 24 (69%) | 21 (70%) | 21 (70%) | 18 (69%) |
| Female | 11 (31%) | 9 (30%) | 9 (30%) | 8 (31%) |
| **Years of Experience** |  |  |  |  |
| 1 – 5 years | 19 (54%) | 17 (57%) | 18 (60%) | 15 (58%) |
| 6 – 10 years | 13 (37%) | 10 (33%) | 9 (30%) | 8 (31%) |
| >10 years | 3 (9%) | 3 (10%) | 3 (10%) | 3 (12%) |
| **Area of clinical expertise** \* |  |  |  |  |
| Emergency and critical care | 26 (74%) | 23 (77%) | 24 (80%) | 21 (81%) |
| Surgical specialties | 4 (11%) | 3 (10%) | 3 (10% | 2 (8%) |
| Otorhinolaryngology | 2 (6%) | 1 (3%) | 1 (3%) | 1 (4%) |
| Primary and family care | 2 (6%) | 2 (7%) | 2 (7%) | 2 (8%) |
| Pediatric specialties | 1 (3%) | 1 (3%) | 1 (3%) | 1 (4%) |
| Women’s health | 1 (3%) | 1 (3%) | 0 (0%) | 0 (0%) |

\* An individual may have multiple areas of expertise; variable may sum to >100%

**Supplemental Table S6.** Familiarity of participants with LLMs prior to the valiDATAthon. A total of 30 of 35 clinical experts completed the baseline questionnaire.

| **Question** | **N (%)** |
|---|---|
| **Prior use of LLM (N=30)** |  |
| Regularly | 15 (50%) |
| Occasionally | 12 (40%) |
| Once or twice | 1 (3%) |
| Never | 2 (7%) |
| **Context of using LLM (N=28)\*** |  |
| Personal use | 24 (86%) |
| Education | 21 (75%) |
| Clinical practice | 21 (75%) |
| Research | 18 (64%) |
| **Most commonly used LLMs (N=26)\*** |  |
| ChatGPT | 21 (81%) |
| Gemini | 5 (19%) |
| Grok | 3 (12%) |
| Others | 9 (35%) |
| **Current understanding of how LLMs work (N=30)** |  |
| Very limited understanding | 6 (20%) |
| Limited understanding | 6 (20%) |
| Moderate understanding | 13 (43%) |
| Good understanding | 5 (17%) |
| Excellent understanding | 0 (0%) |
| **Aware of potential limitations of using LLMs in healthcare (N=30)** |  |
| Yes | 14 (47%) |
| Somewhat | 10 (33%) |
| No | 6 (20%) |

\* The question allowed more than one answer; percentages don’t add up to 100%

**Supplemental Table S7.** Experience of participants during valiDATAthon. A total of 30 of 35 clinical experts completed the post-valiDATAthon questionnaire.

| **Question** | **N (%)** |
|---|---|
| **How mentally demanding the scoring activity was (N=30)** |  |
| 1 - Not at all demanding | 1 (3%) |
| 2 | 1 (3%) |
| 3 | 3 (10%) |
| 4 | 14 (47%) |
| 5 - Extremely demanding | 11 (37%) |
| **Play a meaningful role in shaping how AI is used in healthcare** |  |
| 1 - Not at all | 0 (0%) |
| 2 | 0 (0%) |
| 3 | 1 (3%) |
| 4 | 7 (23%) |
| 5 - To a great extent | 22 (73%) |

